# Predictive performance and anatomical concordance of deep learning for obstructive sleep apnea screening using lateral cephalograms

**DOI:** 10.64898/2026.12.16.26370713

**Authors:** Yu Fang Liao, Zin Zin Kyaw Sint, Jiaxin Ou, Jing Hao Ng, Na Yu, Jocelyn Kang Li Hor, Song Tar Toh, Adele Tan, Ning-Hung Chen, Daniel Shu Wei Ting, Kabilan Elangovan, Elaine Li Yen Tan

## Abstract

Obstructive sleep apnea (OSA) is a common sleep disorder but is largely undiagnosed. In East Asian populations, craniofacial anatomy is a major contributor to risk. Lateral cephalograms are routinely acquired in orthodontic practice and show much of this anatomy, but most clinicians are unfamiliar with the features that suggest OSA risk. Deep learning can extract this information automatically. Before such a model can be used clinically, however, it is important to check whether its predictions rest on anatomy that clinicians recognize as relevant. We developed a convolutional neural network model to classify patients as referable or non-referable for a sleep study from lateral cephalograms, with referable defined as an apnea–hypopnea index (AHI) ≥15 events/h and compared the image regions driving its predictions with regions outlined by clinicians. Lateral cephalograms and polysomnography results were retrospectively obtained from 350 adults at a tertiary hospital in Taiwan (2013–2024). Thirty configurations of five ImageNet-pretrained backbones with a squeeze-and-excitation attention block were compared, and an Xception-based model was selected. Grad-CAM and LayerCAM heatmaps for 40 test-set images were then compared with regions outlined independently by three clinicians. Mean area under the receiver operating characteristic curve (AUC) across five partition models was 0.773 on a 70-patient internal test set, which also contributed to model selection. Increasing the activation threshold from 0.1 to 0.9 improved heatmap Containment Ratio (CR) within clinician-defined consensus regions from 0.42 to 0.79 for Grad-CAM and 0.41 to 0.84 for LayerCAM. Despite limited training data, the model demonstrated moderate discrimination, with high-activation regions predominantly localized within clinically relevant anatomy. These findings highlight the value of complementing predictive performance with anatomical concordance assessment in developing deep learning models for OSA risk assessment.

**Author summary:** A side view dental X-ray shows the jaws and part of the airway. An orthodontist may already have this image when a patient mentions loud snoring or waking unrefreshed. We asked whether information in the image could help identify adults whose sleep study showed moderate or severe sleep apnea. Using X-rays from 350 adults evaluated for sleep apnea at one hospital in Taiwan and trained an artificial intelligence model to estimate, from these images alone, whether a patient should be referred for a sleep study. The model distinguished moderately well between patients who needed referral and those who did not, including on images not used to train it. Three clinicians independently outlined the areas they would examine, and we compared their outline with the areas the model relied on. The regions that most influenced its predictions fell mostly within the airway and jaw areas that the clinicians had outlined, but they covered little of the area the clinicians considered relevant. A study in orthodontic clinics should test whether adding the score this approach could help flag patients for sleep testing using X-rays that are already routinely taken.

## Introduction

Obstructive sleep apnea (OSA) is a prevalent sleep-related breathing disorder characterized by recurrent upper airway collapse during sleep. Globally, OSA affects nearly one billion adults [1], and moderate-to-severe OSA is associated with cardiovascular disease, metabolic dysfunction, neurocognitive impairment and increased accident risk due to excessive daytime sleepiness [2,3]. Despite these consequences, OSA remains substantially underdiagnosed. In a Singapore community study, most adults with moderate-to-severe sleep-disordered breathing had no prior diagnosis [4]. Access to testing is also limited in some settings: a Taiwanese sleep center study described waits of several months for laboratory polysomnography (PSG) [5].

PSG is the reference diagnostic test for OSA. Home sleep apnea testing (HSAT) is an accessible alternative for patients with high pretest probability, but it has limitations and may require repeat testing [6,7]. Even so, HSAT can shorten the diagnostic pathway: in a Singapore hospital cohort, the time to diagnosis was 21 days with HSAT and 79.8 days with laboratory PSG [6]. At the study hospital in Taiwan, however, National Health Insurance does not cover HSAT, so patients pay out of pocket. This limits access to home testing and all patients currently evaluated for suspected OSA undergo full PSG.

Low-cost screening tools such as the STOP-Bang questionnaire and the Epworth Sleepiness Scale are widely used, but they show limited specificity in Asian populations and do not incorporate craniofacial structural risk factors [8–10]. For screening and triage, identifying patients with clinically significant OSA is particularly important. OSA is defined by a PSG-determined apnea-hypopnea index (AHI) of 5 events/h or more with typical symptoms, 15 events/h or more if predominantly obstructive events in the absence of symptoms [11]. We selected a PSG AHI of at least 15 events/h as the target because it identifies moderate-to-severe OSA in adults. These patients are more likely to benefit from timely diagnostic confirmation and treatment as moderate-to-severe OSA has a stronger correlation with adverse systemic health outcomes [12–15]. The clinical aim was to identify patients who may warrant priority referral for sleep evaluation.

Craniofacial anatomy is a major contributor to OSA risk in East Asian populations, particularly among non-obese individuals [16–18]. Mandibular retrognathia, a steep mandibular plane angle, a vertical growth pattern, a narrow or deep palate, a large tongue and an inferiorly positioned hyoid bone have been consistently associated with OSA risk and severity [19–28]. Many of these features are visible on lateral cephalograms, which are acquired routinely in orthodontic practice, and craniofacial features assessed during routine dental evaluation are associated with OSA risk [26]. These findings also matter for orthodontic diagnosis and treatment planning.

Lateral cephalograms are a core part of orthodontic records, and orthodontists are well placed to recognize craniofacial patterns associated with elevated OSA risk. Their expertise in craniofacial growth, combined with regular visits, creates an opportunity to identify risk before untreated disease affects neurocognitive, behavioral, cardiovascular and facial development. The American Association of Orthodontists has emphasized the orthodontist’s role in OSA screening, referral and interdisciplinary care [29]. Undiagnosed moderate-to-severe OSA may influence orthodontic biomechanics, extraction decisions, orthognathic surgical planning and perioperative airway risk [29]. Identifying elevated OSA risk within routine orthodontic workflows could therefore support safer, functionally aware treatment planning while facilitating timely referral for definitive sleep evaluation. Radiographic signs on lateral cephalograms such as an inferiorly positioned hyoid or reduced maxillary or mandibular length may also suggest airway compromise [17, 20, 21, 30, 31] Automated analysis could extract this clinically meaningful information from routine imaging without adding burden to clinicians or patients.

Despite this opportunity, OSA risk is not routinely assessed on lateral cephalograms or by orthodontists. In a survey of orthodontists in the United States, 38% reported doing no OSA screening at all, primarily due to a lack of confidence in their ability to screen for OSA [32]. Manual interpretation for OSA risk is time-consuming, subjective and not standardized, and most orthodontists do not systematically apply these markers in routine care. Cephalometric radiographs also have inherent limitations such as the patient’s upright positioning and awake state in cephalometric radiographs. Head positioning during image acquisition significantly affects upper airway measurements, which reduces the reliability of the resultant airway analysis [29].

Deep learning offers a practical way to address some of these limitations. Several studies have reported that convolutional neural networks (CNNs) can discriminate OSA risk from lateral cephalograms, supporting the premise that these images contain sufficient anatomical signal for screening [33–35]. These studies used datasets of approximately 1000 images or more [33,35], and one compared only patients at the extremes of severity [33]. Many institutions lack large, paired imaging–PSG datasets, which limits translation and makes it difficult to develop locally deployable tools. A second barrier is trust. A classifier can achieve good accuracy by relying on features unrelated to disease, such as acquisition artifacts, text markers or site differences. Such shortcuts have been documented for deep learning models of radiographs [36,37]. They are invisible in accuracy metrics. Before clinicians can rely on such a model, they need evidence that its predictions rest on anatomy they recognize as relevant. To our knowledge, no previous study of lateral cephalograms has compared the image regions driving predictions quantitatively with clinician-annotated anatomy.

Accordingly, this study evaluates a deliberately constrained, image-only deep learning approach designed for real-world feasibility. Using a modest PSG-labeled lateral cephalogram dataset, we developed and internally validated a CNN to identify patients with moderate-to-severe OSA (AHI ≥15 events/h). We then asked whether the image regions driving its predictions coincided with regions that clinicians independently identified as relevant to OSA. By prioritizing workflow compatibility, data efficiency and interpretability, this work aims to establish a foundation for AI-assisted OSA screening that can be adopted in dental settings and adapted by other institutions facing similar data constraints.

## Materials and methods

### Ethics statement

This study was approved by the Institutional Review Board of Chang Gung Medical Foundation, Taiwan (IRB No.202501068B0; approval date: 29 August 2025). The requirement for informed consent was waived by the IRB. We thank staff at Chang Gung Memorial Hospital, National Dental Centre Singapore, and the SingHealth AI Office for their support. The authors report no financial disclosures or competing interests.

### Study population

We retrospectively identified adults evaluated for OSA at Chang Gung Memorial Hospital, Taoyuan, Taiwan, between 1 January 2013 and 31 December 2024. Eligibility required an attended PSG with a recorded AHI and a diagnostically adequate lateral cephalogram. Patients with incomplete PSG data or non-diagnostic images were excluded.

Referable status was defined retrospectively from the PSG result. Patients with AHI ≥ 15 events/h formed the positive referable class, and patients with AHI < 15 events/h, who had mild or no OSA, formed the comparison non-referable class. The AHI ≥15 threshold corresponds to moderate-to-severe OSA, the practical target for referral-focused screening. The positive referable class comprised patients with AHI ≥15 events/h. The comparison non-referable class (AHI <15 events/h) included patients with mild or no OSA. Lateral cephalograms were acquired on three radiographic units [EBM, FUJIFILM Corporation, FUJI PHOTO FILMCo., ltd.], with image sizes ranging from 683 × 843 to 2812 × 2148 pixels.

### Sample size

A sample size of approximately 300 patients was deemed sufficient for screening-oriented model development. Based on Hanley–McNeil variance estimates for the area under the receiver operating characteristic curve (AUC), and assuming an anticipated AUC range of 0.70–0.90 informed by prior literature, this sample size yields an estimated 95% confidence interval width of approximately 4–7%. This level of precision is appropriate for evaluating clinically meaningful discrimination in a screening context. The sample size rationale was reviewed by an independent biostatistician.

### Data partitioning

Patients were randomly assigned at the patient level to a development set (n = 280) and a held-out test set (n = 70; 48 referable, 22 non-referable), so that no patient contributed images to more than one subset. For initial screening of configurations, the development set was divided into a training set (n = 241) and a validation set (n = 39). For the shortlisted configurations, five train–validation partitions of the development set were generated, each with a validation set of approximately 35 patients. The five validation sets did not overlap, and the test set was identical for all partitions.

### Image preprocessing

Lateral cephalograms were cropped to 1550 × 1600 pixels using batch cropping setting. Images smaller than this in either dimension were used without cropping. Each image was resized directly to 300 × 300 pixels using nearest-neighbor interpolation, without padding; for cropped images, this changed the aspect ratio by approximately 3%. Images were converted to three channels to match the ImageNet-pretrained input and normalized with each backbone’s preprocessing function (for Xception, scaling to [−1, 1]). An input size of 300 pixels was chosen to retain more anatomical detail than the 224 pixels commonly used for ImageNet classification, while remaining close to the 299-pixel native input of Xception and InceptionV3. Training and evaluation images were resized identically, without random cropping, so that the apparent size of anatomical structures did not differ systematically between training and test. This avoids the train–test resolution discrepancy described by Touvron et al. [38].

### Model architecture

The classifier was built on an Xception backbone [39] initialized with weights pretrained on ImageNet [40], with the original classification layers removed. The backbone’s final feature map (10 × 10 × 2048 for a 300 × 300 pixel input) was passed to a squeeze-and-excitation (SE) attention block [41]. The block was retained from our earlier work [42], where it was introduced to recalibrate channel-wise feature responses; that work compared an attention-enhanced model with a DenseNet201 baseline under different training protocols, and the comparison is not repeated here.

The SE block reweighted each of the 2048 feature channels using weights computed from the globally pooled channel responses, so that informative channels could be emphasized while the 10 × 10 spatial layout was preserved. The classification head consisted of global average pooling, two fully connected layers with dropout and batch normalization, and a single sigmoid output unit. The model output is the predicted probability that the patient is referable, p = σ(z), where z is the pre-sigmoid logit. The same SE block and classification head were used with all five backbones evaluated during development: Xception, InceptionV3 [43], DenseNet201 [44], ResNet50V2 [45] and EfficientNetB0 [46].

### Training procedure

In this study, model training was conducted using a GeForce RTX 4090 GPU (NVIDIA) with 24 GB and Intel ® also used as hardware component with Core(™) i9-12900k. For this purpose, Keras (https://keras.io/ja/) was utilized with TensorFlow version 2.10.1(https://www.tensorflow.org/) and Python programming language version 3.10.19.

Models were trained with the Adam optimizer [47] and binary cross-entropy loss in three consecutive phases of progressive fine-tuning. In phase 0, the backbone was frozen and only the attention block and classification head were trained. In phase 1, the upper part of the backbone was unfrozen, and in phase 2 all backbone layers were unfrozen, with the learning rate reduced at each phase. Backbone batch-normalization layers were kept frozen throughout, so that their ImageNet statistics were retained. In phases 1 and 2, early stopping on validation AUC was applied, and in every phase the checkpoint with the highest validation AUC was saved and evaluated as a separate candidate. To address class imbalance, each training epoch was drawn with replacement to contain equal numbers of images per class (1000 or 2000 per class). Validation and test images were not resampled. Training images were augmented by horizontal flipping and by mixup [48] applied within each batch.

### Model selection and operating threshold

Model selection had two stages. In stage 1, 30 configurations (five backbones, two oversampling levels and the best checkpoint from each of three training phases) were trained on the 241/39 split and ranked by the mean of validation and test AUC. In stage 2, the three highest-ranked configurations were retrained on each of the five partitions. The final architecture was chosen on mean test AUC and on agreement between validation and test AUC across partitions. Because a single model was intended for deployment, one partition model was then selected: partition 3, the only Xception partition model whose validation and test AUC both exceeded the partition means and that met the sensitivity target of 0.80 at its validation-derived threshold (S4 Table). Threshold analyses for partitions 3 and 4 are given in S1 and S2 Tables. Because validation sets of approximately 35 patients gave unstable AUC estimates (for example, the configuration with the highest validation AUC had a test AUC of 0.653), the held-out test set was also used to rank configurations and select the final partition model. Test-set performance of the selected model is therefore optimistic. Had selection relied on validation AUC alone, the chosen models would have achieved test AUCs of 0.653 to 0.791, compared with 0.834 for the selected model.

The operating threshold was set on the selected model’s validation predictions, as the highest threshold that achieved a sensitivity of at least 0.80. This gave a threshold of 0.60, at which validation sensitivity was 0.80 and specificity 0.60 (S1 Table). Sensitivity was prioritized because the model is intended for triage: a missed referable patient carries greater clinical cost than a referral for confirmatory sleep testing.

### Performance evaluation

Discrimination was summarized by the AUC. At the operating threshold we report sensitivity, specificity, balanced accuracy, positive predictive value (PPV) and negative predictive value (NPV). Because the prevalence of AHI ≥15 in this sleep-clinic cohort is higher than expected in orthodontic patients, PPV and NPV were also calculated for illustrative lower prevalences. 95% confidence intervals (CIs) for proportions were calculated with the Wilson score method. CIs for Containment Ratio (CR) and Dice Similarity Coefficient (DSC) were obtained by bootstrap resampling of images (1000 resamples).

### Clinical basis for anatomical concordance

For OSA, the relevant anatomy on lateral cephalograms is well characterized and includes a narrowed posterior airway space, an elongated or thickened soft palate, an inferiorly positioned hyoid bone and retrognathia [49]. We therefore asked whether the image regions driving the model’s predictions coincided with regions that clinicians independently identified as relevant to OSA. To answer this, we generated attribution maps showing which parts of each image contributed most to the prediction and compared them quantitatively with regions outlined independently by three clinicians. Quantitative comparison against clinician annotations, rather than visual inspection alone, has been recommended for evaluating explanation methods in medical imaging [50]. Previous studies of lateral cephalograms have described attribution maps qualitatively, and one noted that it was difficult to indicate exactly where and how much information the model used [34].

### Gradient-based attribution mapping

Attribution maps were computed with Grad-CAM [51] and LayerCAM [52] at the output of the SE block (10 × 10 × 2048), using gradients of the pre-sigmoid logit z. With A_c the activation of channel c and g_c = ∂z/∂A_c, Grad-CAM is ReLU(Σ_c g_c A_c) and LayerCAM is Σ_c ReLU(g_c) A_c. Because global average pooling directly follows this layer, g_c is spatially constant. Grad-CAM therefore equals HiResCAM [53], and LayerCAM reduces to channel-wise weighting. The two methods thus differ only in their treatment of channels with negative gradients: Grad-CAM subtracts them and shows net evidence, whereas LayerCAM discards them and shows all positive evidence, which Grad-CAM can cancel. Grad-CAM served as the reference method, and LayerCAM tested whether alignment with annotations depended on that design choice. Maps were bilinearly upsampled to 300 × 300 and min–max normalized per image. Perturbation methods [54] and pixel-level attributions [55] were not used because of their computational cost, their sensitivity to baseline choices and known sanity-check failures [56]. The alignment analysis used maps of evidence for referral.

### Clinician annotation and consensus

Forty lateral cephalograms were randomly selected from the held-out test set for annotation, stratified by class (20 referable, 20 non-referable). Three clinicians (YFL, JHN, JKLH) with 29 years, 9 and 5 years of experience in dental sleep medicine respectively independently outlined the anatomical regions on the lateral cephalogram used in their assessment of OSA risk. The regions included lateral cephalometric parameters reported to be associated to presence and/or severity of OSA, such as the anterior cranial base length, maxillary and mandibular sagittal relationship, soft palate thickness and length, tongue size, facial axis, mandibular plane angle, hyoid bone position and airway length. Annotators used the polygon segmentation tool in Roboflow (Roboflow, Inc., Des Moines, IA, USA; accessed 11 September 2026). They were blinded to each patient’s AHI, to the model’s predictions and heatmaps, and to each other’s annotations. Annotations were exported in COCO format. For each image, the three annotations were combined into a consensus region, defined as the area marked by at least two of the three annotators, which served as the reference for the heatmap comparison. Inter-annotator agreement was assessed for each image in two ways. The Dice similarity coefficient [57] was calculated for each pair of annotators and averaged over the three pairs. Fleiss’ κ [58] was calculated across all pixels, treating each pixel as rated by three annotators as inside or outside the region of interest.

### Quantitative assessment of anatomical concordance

Each heatmap was binarized by retaining pixels with activation values at or above a threshold \(t\), varied from 0.1 to 0.9 in increments of 0.1 to evaluate anatomical concordance across progressively higher activation thresholds. The resulting highlighted region was compared with the clinician-defined consensus region using two complementary metrics: the Containment Ratio (CR) and Dice Similarity Coefficient (DSC). The containment ratio quantifies the proportion of the highlighted region contained within the clinician-defined consensus region, providing a directional measure of anatomical concordance:

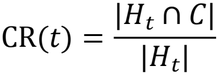

where *H_t_* denotes the thresholded heatmap region, *C* denotes the clinician-defined consensus region, and | ⋅ | denotes the number of pixels within a region. Containment addresses whether the regions highlighted by the model correspond to clinically identified anatomy, without penalizing incomplete coverage of the consensus region.

The Dice similarity coefficient quantifies the overall spatial overlap between the highlighted and consensus regions:

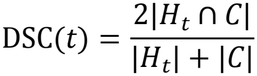

Unlike CR, DSC accounts for both highlighted pixels outside the consensus region and incomplete coverage of the consensus region. Both metrics range from 0 to 1, with higher values indicating greater spatial concordance. Images with empty thresholded heatmaps were excluded from the corresponding metric calculations. Results were aggregated across all eligible annotated images at each threshold.

## Results

### Model architecture and configuration screening

Thirty configurations were trained and evaluated on the 241/39 split. The mean of validation and test AUC ranged from 0.626 to 0.758, and the ten highest-ranked configurations are shown in Table 1. All ten had been fine-tuned beyond phase 0; the best configuration with a frozen backbone (ResNet50V2, 1000 images per class, phase 0) ranked 12th. Seven of the ten used 2000 images per class. EfficientNetB0 performed worst, with its best configuration ranking 18th.

**Table 1.**
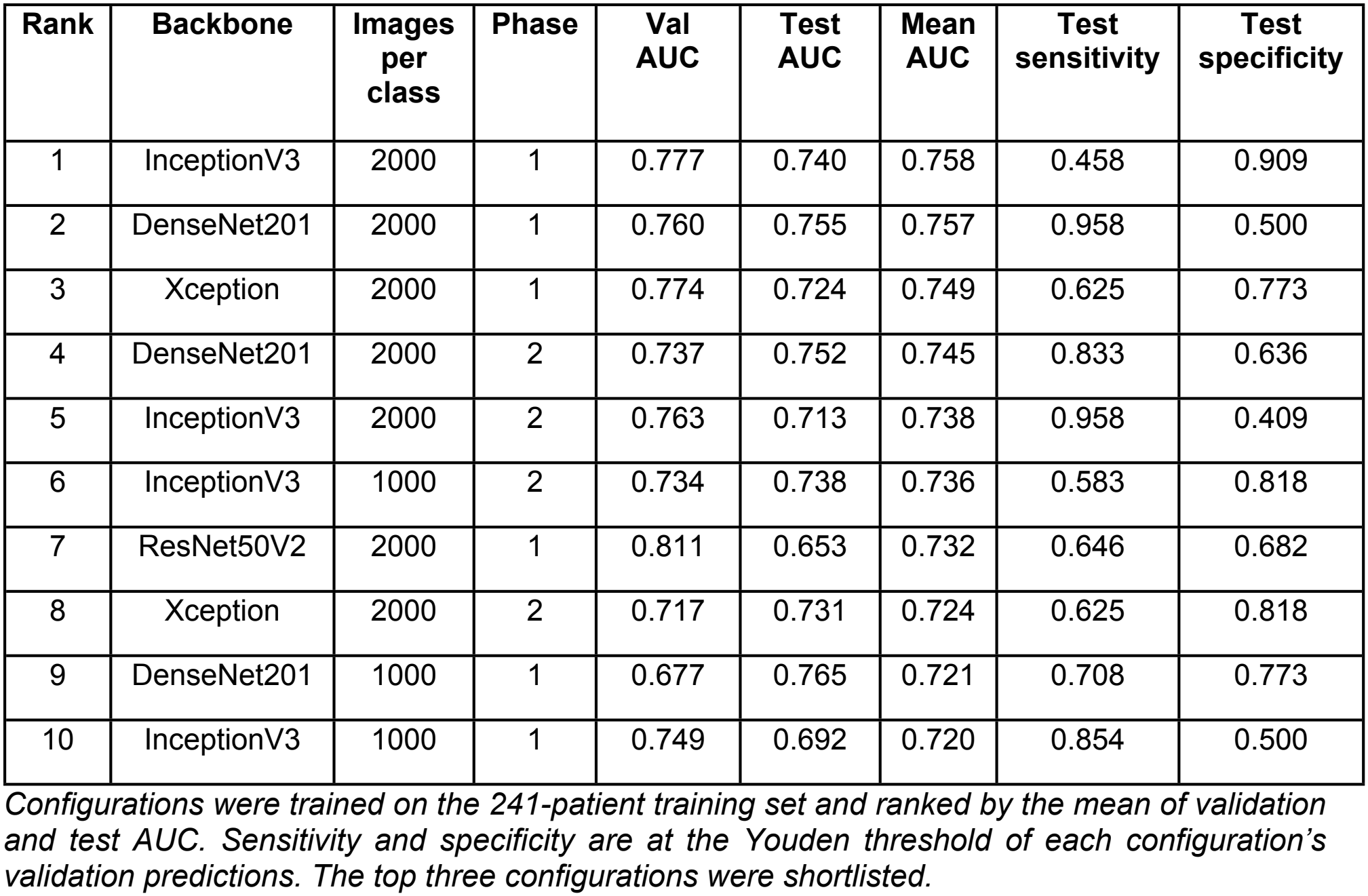
Ten highest-ranked of the 30 screened configurations.

Validation and test AUC often diverged. For example, ResNet50V2 (2000 images per class, phase 1) had the highest validation AUC of any configuration (0.811) but a test AUC of 0.653, so ranking by validation AUC alone would have favored configurations that did not generalize to the test set. The three highest-ranked configurations were InceptionV3, DenseNet201 and Xception, each with 2000 images per class and trained to the end of phase 1, with mean AUCs of 0.758, 0.757 and 0.749. These were shortlisted for evaluation across the five partitions.

### Cross-partition comparison of selected models

Table 2 shows the validation and test AUC of the three shortlisted configurations on each partition, Fig 1 shows the corresponding test-set ROC curves graphically, and Table 3 summarizes further selection measures. DenseNet201 had the highest mean validation AUC (0.794) but a lower mean test of (0.751) and its test AUC varied most across partitions (SD 0.080. Xception had the highest mean test AUC (0.773, SD 0.042) and was the only configuration whose mean test AUC matched its mean validation AUC (0.771). Validation sets contained about 35 patients each, so validation AUC estimates were imprecise, and the differences in mean test AUC between configurations were small and were not tested formally. Xception was selected because it had the highest expected test performance of a single partition model and because its validation performance carried over to the test set. Xception and DenseNet201 had the same mean of validation and test AUC (0.772), but Xception had the higher mean test AUC and the smallest validation-to-test change, and its test AUC caried half as much across partitions (SD 0.042 vs 0.080).

**Figure 1:**
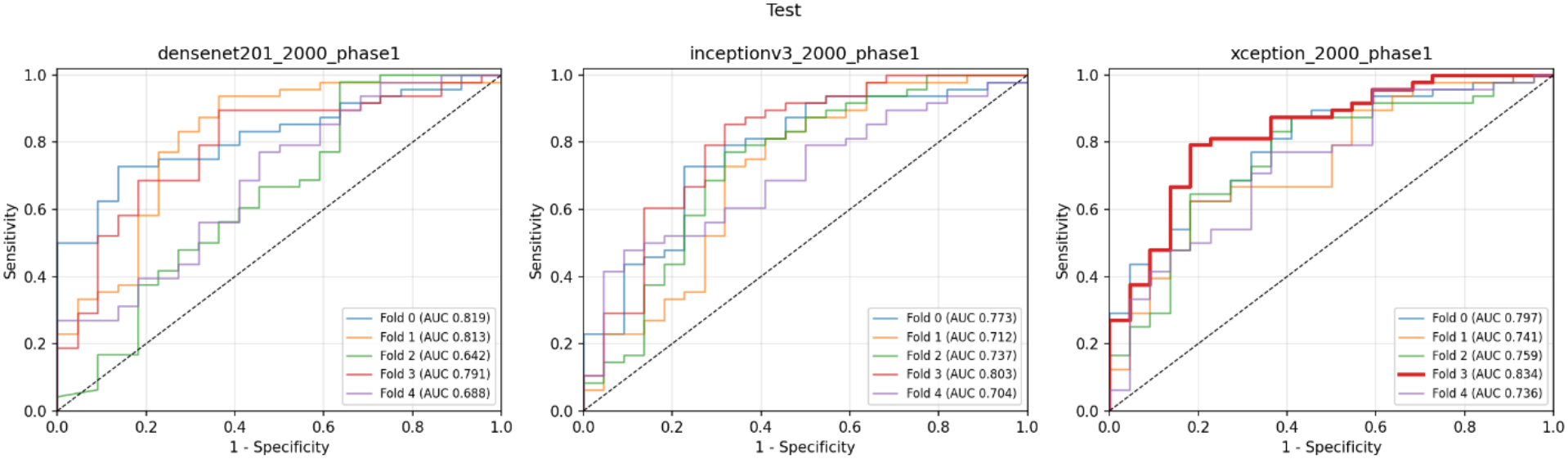
AUC of 5 folds across the 3 shortlisted configurations.

**Table 2.** Validation and test AUC of the shortlisted configurations across five partitions.

| **Partition** | **DenseNet201** | **InceptionV3** | **Xception** |
|---|---|---|---|
| 0 | 0.0669/0.819 | 0.723 / 0.773 | 0.734 / 0.797 |
| 1 | 0.804/0.813 | 0.824 / 0.712 | 0.792 / 0.741 |
| 2 | 0.814/0.642 | 0.686 / 0.737 | 0.693 / 0.759 |
| 3 | 0.892/0.791 | 0.872 / 0.803 | 0.784 / 0.834 |
| 4 | 0.792/0.688 | 0.830 / 0.704 | 0.852 / 0.736 |
| Mean (SD) | 0.794 (0.080/ 0.751 (0.080) | 0.787 (0.079) / 0.746 (0.042) | 0.771 (0.060) / 0.773 (0.042) |
| **Change from validation to test** | -0.043 | −0.041 | +0.002 |

*Values are validation AUC / test AUC. All configurations used 2000 images per class and were trained to the end of phase 1. The test set (n = 70; 48 referable, 22 non-referable) was common to all partitions.*

**Table 3.**
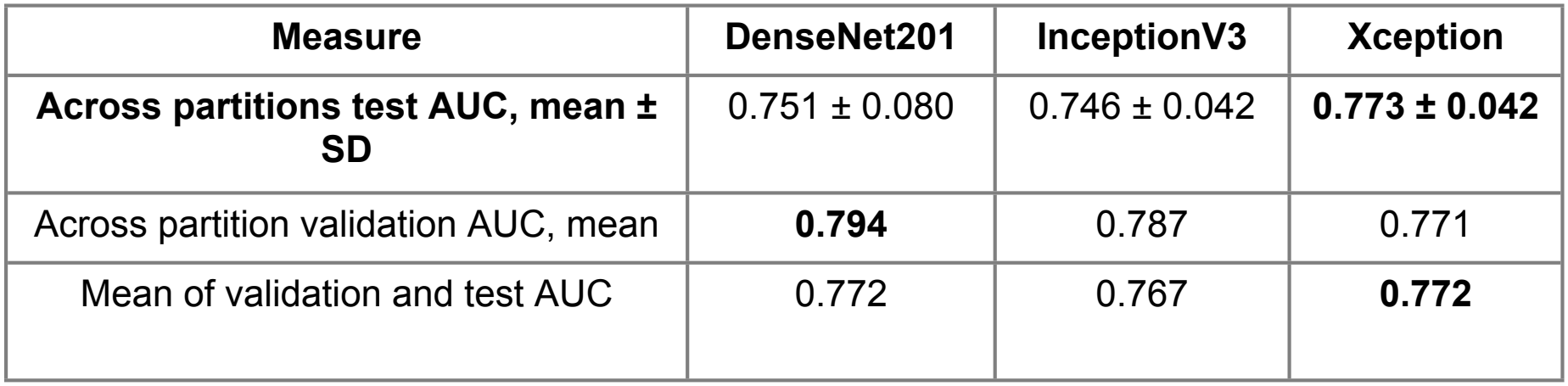
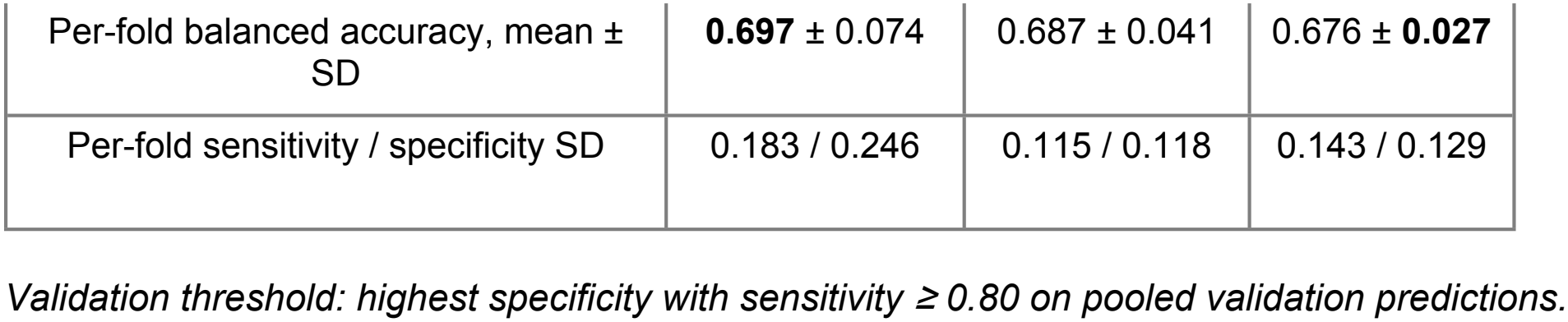
Selection measures for the shortlisted configurations.

| **Measure** | **DenseNet201** | **InceptionV3** | **Xception** |
|---|---|---|---|
| **Across partitions test AUC, mean ± SD** | 0.751 ± 0.080 | 0.746 ± 0.042 | **0.773 ± 0.042** |
| Across partition validation AUC, mean | **0.794** | 0.787 | 0.771 |
| Mean of validation and test AUC | 0.772 | 0.767 | **0.772** |
| Per-fold balanced accuracy, mean ± SD | **0.697** ± 0.074 | 0.687 ± 0.041 | 0.676 ± **0.027** |
| Per-fold sensitivity / specificity SD | 0.183 / 0.246 | 0.115 / 0.118 | 0.143 / 0.129 |

*Validation threshold: highest specificity with sensitivity ≥ 0.80 on pooled validation predictions.*

### Performance of the selected model

On the internal test set, the selected Xception partition model achieved an AUC of 0.834 (Fig 1). At the operating threshold of 0.60 it identified 40 of 48 referable patients (sensitivity 0.83, 95% CI 0.70–0.91) and correctly classified 14 of 22 non-referable patients (specificity 0.64, 95% CI 0.43–0.80) (S1 Table). Validation sensitivity at this threshold (0.80) was maintained on the test set. Balanced accuracy was 0.73.

### Inter-annotator agreement

Agreement between the three clinicians was high. The mean pairwise DSC was 0.89 (range across images 0.85–0.92) (S3 Table), and Fleiss’ κ was 0.816 (95% CI 0.807–0.826). At the operating threshold, the 40 annotated images comprised 19 true positives, 8 false positives, 12 true negatives and 1 false negative.

### Alignment between attribution maps and clinician annotations

CR increased steadily as the heatmap threshold was raised, for both methods (Table 4, Fig 2). At a threshold of 0.1, 42% of the Grad-CAM region and 41% of the LayerCAM region lay within the clinicians’ consensus region. At 0.9, these proportions were 79% and 84%. The more concentrated the model’s evidence, the more of it fell on clinician-defined anatomy. LayerCAM had higher containment than Grad-CAM from a threshold of 0.3 upward, although the confidence intervals overlapped. DSC was highest at low thresholds (Grad-CAM 0.535 at 0.2; LayerCAM 0.641 at 0.3) and fell as the highlighted region shrank. LayerCAM had higher DSC at every threshold.

**Figure 2.**
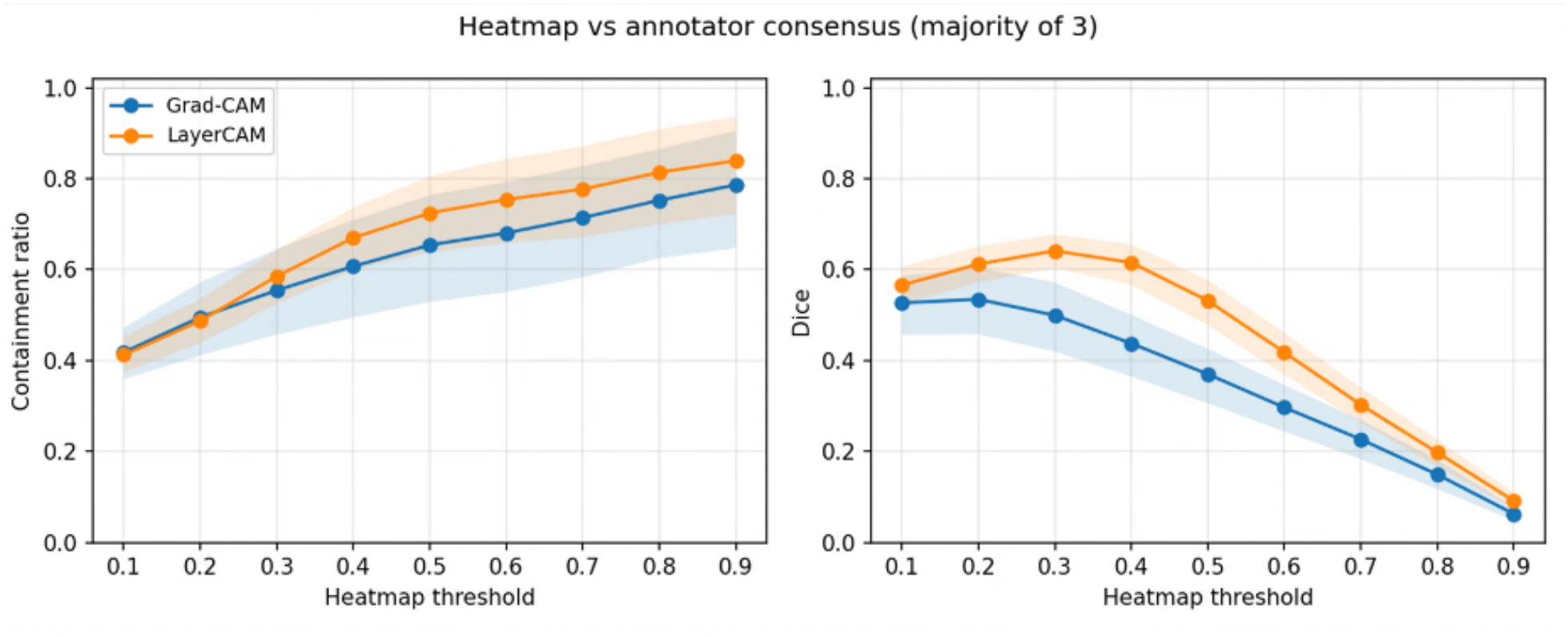
Alignment of heatmap regions and annotators’ consensus.

**Table 4.** Agreement between attribution maps and the clinician consensus region.

| **Threshold** | **CR, Grad-CAM** | **CR, LayerCAM** | **DSC, Grad-CAM** | **DSC, LayerCAM** |
|---|---|---|---|---|
| 0.1 | 0.418<br>(0.359–0.471) | 0.412<br>(0.373–0.452) | 0.527<br>(0.456–0.587) | 0.566<br>(0.523–0.606) |
| 0.2 | 0.495<br>(0.411–0.572) | 0.487<br>(0.439–0.536) | **0.535**<br>(0.458–0.605) | 0.612<br>(0.572–0.651) |
| 0.3 | 0.555<br>(0.457–0.645) | 0.585<br>(0.525–0.644) | 0.500<br>(0.420–0.572) | **0.641**<br>(0.604–0.678) |
| 0.4 | 0.607<br>(0.495–0.709) | 0.670<br>(0.598–0.737) | 0.438<br>(0.365–0.500) | 0.615<br>(0.567–0.656) |
| 0.5 | 0.654<br>(0.529–0.764) | 0.725<br>(0.638–0.806) | 0.370<br>(0.306–0.426) | 0.532<br>(0.478–0.577) |
| 0.6 | 0.681<br>(0.551–0.793) | 0.754<br>(0.658–0.844) | 0.297<br>(0.244–0.346) | 0.418<br>(0.369–0.461) |
| 0.7 | 0.714<br>(0.583–0.828) | 0.777<br>(0.671–0.871) | 0.227<br>(0.183–0.269) | 0.303<br>(0.264–0.340) |
| 0.8 | 0.752<br>(0.625–0.866) | 0.814<br>(0.700–0.909) | 0.149<br>(0.117–0.182) | 0.197<br>(0.167–0.226) |
| 0.9 | 0.786<br>(0.648–0.906) | 0.840<br>(0.723–0.937) | 0.063<br>(0.047–0.078) | 0.091<br>(0.075–0.109) |

*Values are means with 95% bootstrap confidence intervals (1000 resamples of images). Containment is the proportion of the highlighted region inside the consensus region; Dice is the overlap between the highlighted region and the consensus region.*

The two methods differed in how they represented competing evidence. Because Grad-CAM sums supporting and opposing channels at each location before rectification, each location is attributed to whichever side its net evidence favors. When evidence on one side predominated throughout the image, the map for the other side was empty. This occurred mainly in negative predictions: the Grad-CAM map of evidence for referral was empty in 14 of 40 annotated images. LayerCAM produced maps for both sides in every image and located features supporting referral even where they were outweighed, including in images the model classified as negative. Representative examples are shown in Figs 3 and 4.

**Figure 3:**
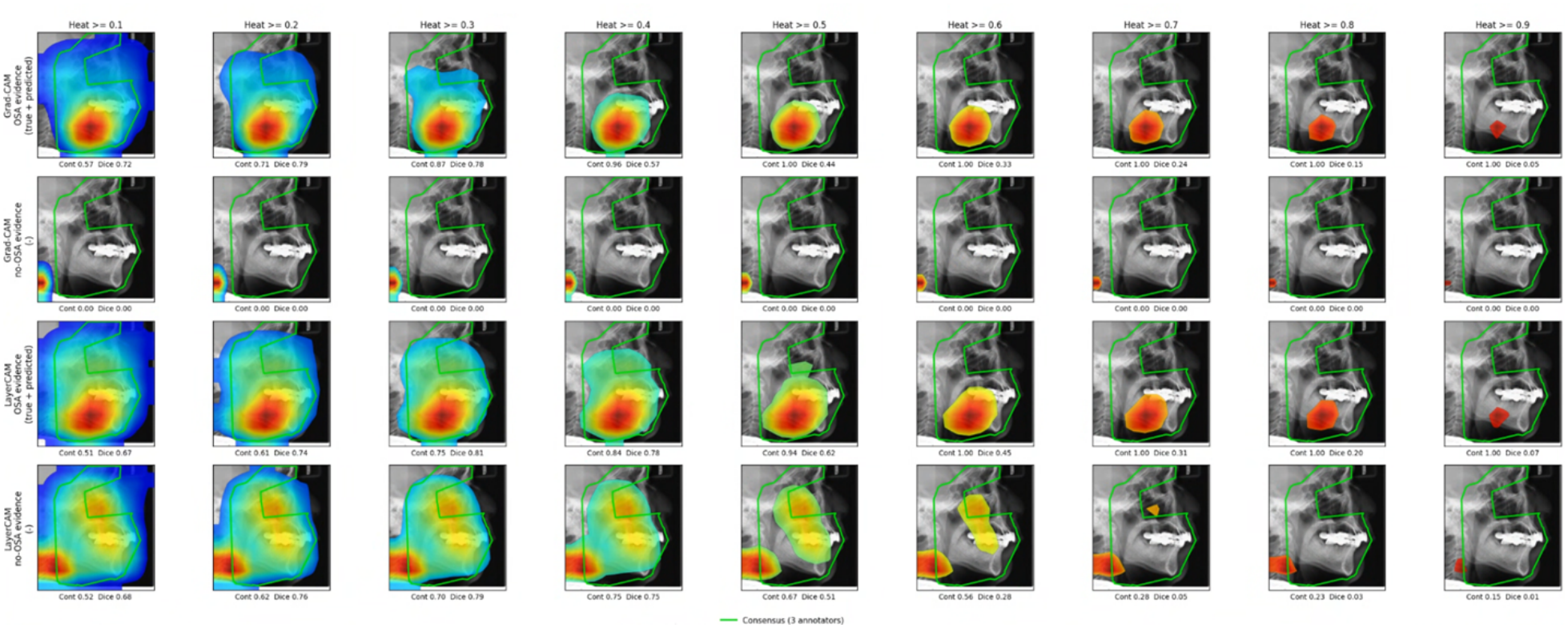
Representative Grad-CAM and LayerCAM with clinician consensus regions (TP).

**Figure 4:**
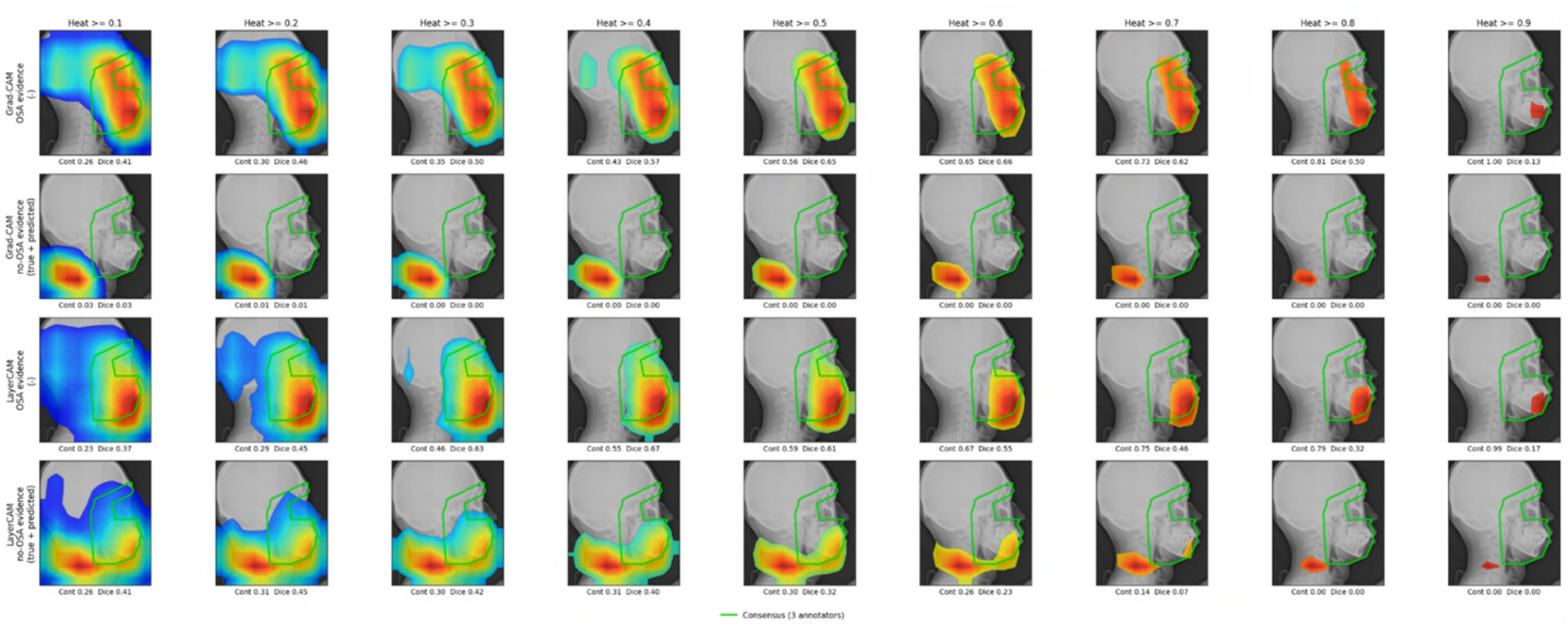
Representative Grad-CAM and LayerCAM with clinician consensus regions (TN).

## Discussion

### Principal findings

In this study, the predictions of a deep learning model developed using 350 PSG-labeled lateral cephalograms rested mainly on anatomy that clinicians recognize as relevant to OSA. At the highest heatmap thresholds, about four-fifths of the highlighted area lay within the consensus region outlined by three blinded clinicians, so the model’s strongest evidence was located on recognized craniofacial and airway structures. Mean AUC across five partition models was 0.77 on the internal test set, which also contributed to model selection. A model developed on a modest dataset can thus learn clinically aligned features and retain moderate discrimination on test images not used for training, which supports the feasibility of OSA triage from lateral cephalograms.

### Clinical implications

If independently validated in dental practice, the model could help orthodontists and general dentists without formal training in sleep medicine identify adults who may warrant referral for suspected moderate-to-severe OSA (AHI≥15 events/h). Because the model uses lateral cephalograms already acquired for orthodontic care, OSA risk could be assessed without additional imaging, cost or burden to patients. The model is intended to prompt referral for sleep testing, not to diagnose OSA. In practice, the output would be presented as a referral flag alongside the routine cephalometric analysis. A positive flag would prompt the orthodontist to take a focused sleep history, administer a validated questionnaire such as STOP-BANG, and examine for other signs such as elevated body mass index (BMI) and increased neck circumference. The clinician can then explain the patient’s potential risk and discuss referral to a sleep physician for PSG or HSAT. An unflagged patient with symptoms may still warrant referral, including for mild OSA.

More selective referral could be particularly valuable at the Taiwanese study hospital, where the sleep team uses full, attended PSG. If reviewing the sleep history alongside the model’s classification reduces referrals prompted solely by an incidental airway finding in adults at low clinical risk, it could lower healthcare costs and free up PSG appointments, shortening wait times for patients with greater clinical need. Model-generated attribution maps may support clinical interpretation by enabling clinicians to assess whether highlighted regions correspond to anatomically relevant airway and craniofacial structures. Conversely, attributions associated with imaging artifacts or head positioning may warrant caution when interpreting predictions. However, these maps provide spatial attribution rather than an explanation of underlying anatomical abnormalities and should not be used to localize airway obstruction or guide treatment planning. Their intended role is therefore to support clinician-led interpretation and critical appraisal of model predictions rather than serve as independent diagnostic tools.

Attribution maps could support case-based teaching in orthodontics and dental sleep medicine. Trainees could first identify the soft palate, tongue-base and hyoid bone on an unmarked cephalogram, then compare their interpretation with an expert tracing and the model overlay. Reviewing a false-positive case alongside its PSG result could illustrate how a hotspot can fall on relevant anatomy, even when the classification is incorrect. In a rib fracture study, medical students interpreted radiographs more accurately with heatmap assistance, although they also agreed with incorrect model predictions at times [59]. An orthodontic teaching study could assess whether trainees subsequently recognize the relevant anatomy on new cases without an overlay.

Such heatmaps could also guide research into anatomical phenotyping of OSA. For example, examiners blinded to the heatmaps could measure the distance from the hyoid bone to the mandibular plane on each cephalogram [23,27]. Investigators could then test whether this distance is greater in patients whose maps highlight the hyoid region than in those whose maps highlight other regions. Standardizing head position and repeating the comparison in an independent cohort could help establish whether the pattern reflects a reproducible anatomical trait. Our study used broad clinician outlines and did not measure these traits or assign phenotypes to individual patients.

### Operating threshold and specificity

The operating threshold was chosen to favor sensitivity, because the model is intended for triage: a missed referable patient has a greater clinical cost than a referral for confirmatory testing. Validation sensitivity at this threshold (0.80) was maintained on the test set (0.83). At a prevalence of typical orthodontic populations, the negative predictive value would be 0.94. Specificity was lower (0.64). This may partly reflect the negative class, which included patients with mild OSA and referred patients with symptoms and craniofacial risk features. In these patients, airway anatomy may predispose to collapse while non-anatomical factors keep the AHI below 15. A previous cephalogram study found that attention maps did not differ between correct and incorrect predictions, and that model outputs increased with OSA severity and correlated with body mass index and neck circumference [34]. Some false positives may reflect patients who are anatomically at risk rather than spurious features, although this could not be confirmed without severity data for these cases. Questionnaire-based screening tools in wide use show a similar trade-off of specificity for sensitivity [10].

### Interpretation of the explainability analysis

Grad-CAM and LayerCAM provide complementary information. Grad-CAM shows where net evidence favored each outcome. LayerCAM shows the evidence on both sides, including evidence that did not prevail. Where both LayerCAM maps highlight the same region, supporting and opposing channels are both active there; this does not mean that a single feature supports both outcomes. CR increased with the heatmap threshold, so the model’s most concentrated evidence lay on clinically recognized anatomy, while weaker evidence was spread more widely (Table 4, Fig 2). Evidence outside the consensus region is not necessarily spurious. The clinicians’ regions may not include all anatomy relevant to OSA, and structures such as the hyoid body, the inferior mandibular border, which provides landmarks for assessing hyoid position relative to the mandibular plane, and the anterior and posterior nasal spines, which define the maxillary sagittal plane, may also carry OSA-related information. Compared with controls, adults with OSA have shown a more inferior hyoid position and less consistently, a shorter maxilla in cephalometric studies [27,49,60].

### Implications for trustworthy model evaluation and selection

The variability in predictive performance across model configurations and data partitions in this study highlights the limitations of relying on a single performance estimate for model selection. Quantitative assessment of model attributions provides a complementary dimension of evaluation by examining their spatial concordance with clinically relevant anatomy. Although such concordance may enhance clinical confidence, it represents only one aspect of explainability and does not establish explanation faithfulness or model trustworthiness [62,63]. A more comprehensive approach to model evaluation should encompass technical considerations, including attribution stability, explanation faithfulness, robustness, calibration and external generalizability [63–66], alongside clinical considerations such as interpretability, decision-making and appropriate reliance on AI [67,68]. Although anatomical concordance was assessed after model selection in this study, its incorporation alongside conventional performance metrics warrants further investigation as a potential criterion for selecting clinically aligned medical imaging AI models.

## Limitations

This study has several limitations. First, the development dataset was modest in size and came from a single center, with lateral cephalograms acquired on three different machines. This heterogeneity reflects routine practice and may reduce dependence on a single device, but it does not establish generalizability. Validation in larger multicenter cohorts is required.

Second, model development used five train–validation partitions with non-overlapping validation sets of approximately 35 patients, rather than conventional k-fold cross-validation, and hyperparameters, including input resolution, were not tuned for individual architectures but kept consistent for fair comparison. The operating threshold was set on a validation set of approximately 35 patients, of whom only 10 were non-referable, so it may be imprecise.

Third, cephalograms and PSG were not acquired at the same time, and changes in weight or airway status between the two could affect the AHI. OSA was also modeled as a binary outcome. Because severity lies on a continuous scale, cases near the threshold are inherently difficult to classify, and the output does not indicate severity. The model used imaging alone, although clinical variables such as body mass index, neck circumference, age, sex and symptom questionnaires are routinely available and may add predictive information. Lateral cephalograms provide a two-dimensional, upright and awake view of the anatomy that predisposes to airway collapse during sleep, not of the collapse itself. OSA is also driven by non-anatomical factors that imaging cannot capture, such as impaired upper airway muscle function, an excessive ventilatory response and a low arousal threshold [61].

Fourth, the explainability analysis has its own limitations. Attribution maps were derived from a 10 × 10 feature grid, which limits spatial precision, and were normalized within each image, so their intensities are not comparable between patients. The heatmaps indicate association rather than causation, and formal sanity checks of the explanation methods were not performed. Anatomical concordance was assessed only for the selected model, precluding comparisons across shortlisted configurations and evaluation of its utility as an additional model selection criterion.

Alignment was assessed on 40 images, stratified by class rather than sampled at the test-set prevalence, and including only one false negative, which precludes conclusions about missed cases. Alignment was not analyzed separately by classification outcome, and only maps of evidence for referral were compared with the annotations. Finally, the effect of heatmaps on clinical decision-making was not evaluated.

## Future work

Future work will focus on generalizability and preparation for clinical use. Recording machine- and protocol-specific metadata would allow device-level effects to be assessed and support deployment across heterogeneous imaging environments. Larger multicenter cohorts, including orthodontic populations, would increase anatomical and demographic diversity and allow population-specific calibration. Prospective silent deployment within routine workflows, in which predictions are recorded but not acted on, would allow real-world performance, operational feasibility and system integration to be evaluated without affecting patient care (Fig 5). Because the model uses lateral cephalograms already acquired for routine care, this approach could be extended to other dental and primary care settings without changing imaging practice. Multi-class models that grade OSA severity could support more precise referral triage, and comparing imaging-only models with multimodal models that incorporate clinical data would help identify the most efficient screening strategy for dental and medical settings.

**Figure 5:**
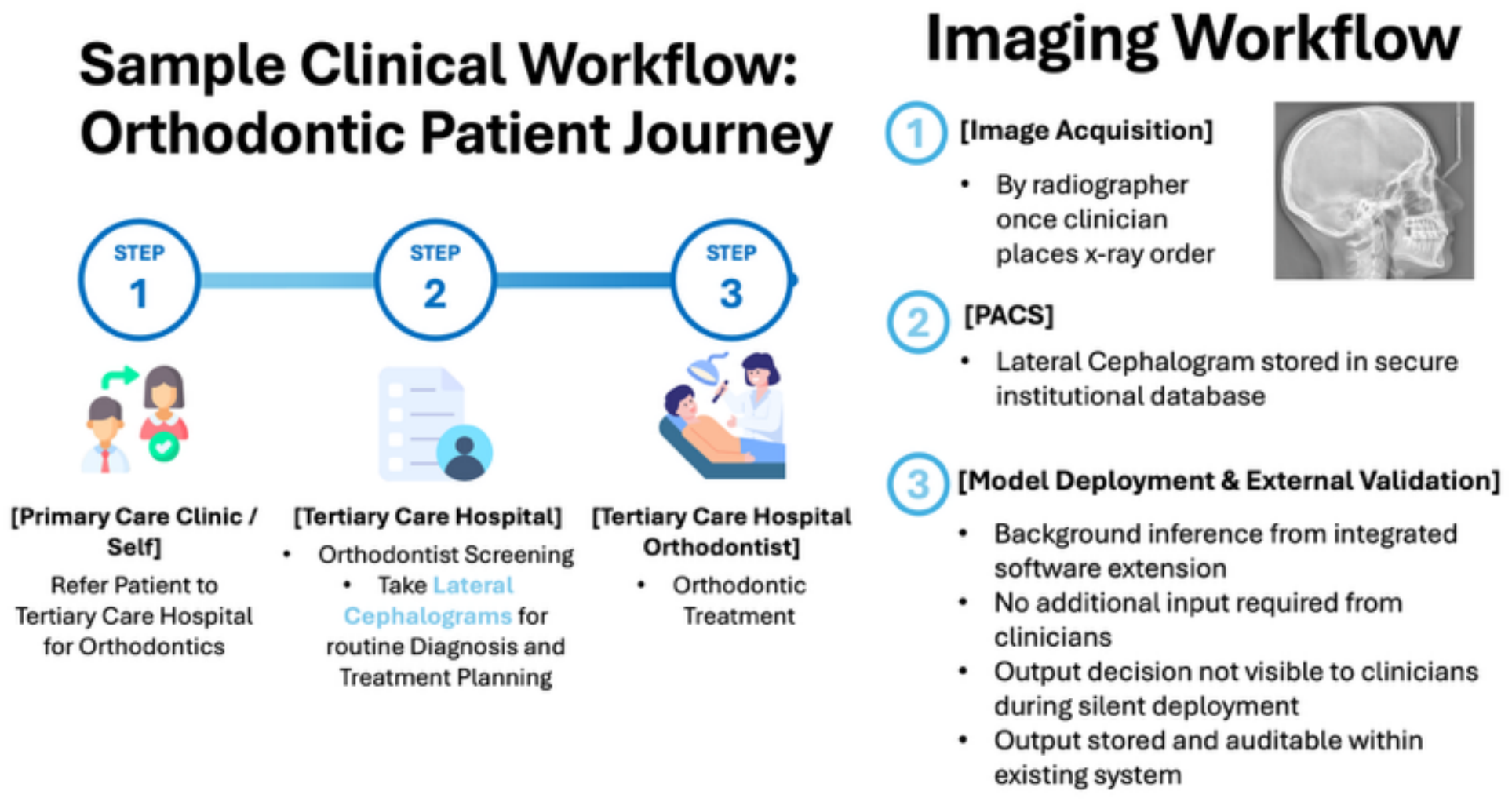
Conceptual illustrative example of prospective clinical silent deployment showing background AI inference integration into routine imaging workflows.

## Conclusions

A deep learning model developed using a modest single-center dataset demonstrated moderate discrimination in identifying patients meeting sleep study referral criteria from routinely acquired lateral cephalograms. Quantitative assessment of model attributions showed that high-activation regions were predominantly localized within clinician-identified anatomy relevant to OSA. These findings highlight the value of complementing predictive performance with anatomical concordance assessment to support clinically interpretable AI-assisted OSA screening and inform future approaches to trustworthy model evaluation and selection. This approach may facilitate opportunistic OSA risk assessment in routine orthodontic care without additional imaging, although independent validation and further assessment of model reliability and clinical utility are required before clinical implementation.

## Data Availability

The data underlying this study comprise lateral cephalograms and associated clinical and polysomnographic records obtained from Chang Gung Memorial Hospital, Taiwan. These data are not publicly available due to patient confidentiality considerations and institutional data governance restrictions. Requests for access may be submitted to the relevant institutional authority at Chang Gung Medical Foundation, subject to institutional approval and applicable ethical and data protection requirements.

## Acknowledgements

The authors acknowledge the clinical and administrative staff at Chang Gung Memorial Hospital for assistance with data retrieval and coordination. We thank Dr. Seyed Ehsan Saffari for statistical advice on sample size estimation and performance evaluation. Institutional support from the National Dental Centre Singapore is gratefully acknowledged. The authors also acknowledge the SingHealth AI Office for guidance on data governance and translational considerations.

## Supporting information

**S1 Table.** Threshold table of sensitivity and specificity for Xception fold 3.

| **Threshold** | **Val sens** | **Val spec** | **Test sens** | **Test spec** |
|---|---|---|---|---|
| 0.00 | 1.00 | 0.00 | 1.000 | 0.000 |
| 0.05 | 0.96 | 0.10 | 1.000 | 0.091 |
| 0.10 | 0.96 | 0.30 | 1.000 | 0.136 |
| 0.15 | 0.96 | 0.40 | 1.000 | 0.227 |
| 0.20 | 0.96 | 0.40 | 0.979 | 0.318 |
| 0.25 | 0.92 | 0.40 | 0.958 | 0.318 |
| 0.30 | 0.92 | 0.40 | 0.958 | 0.409 |
| 0.35 | 0.92 | 0.40 | 0.938 | 0.409 |
| 0.40 | 0.92 | 0.50 | 0.917 | 0.455 |
| 0.45 | 0.92 | 0.60 | 0.896 | 0.455 |
| 0.50 | 0.92 | 0.60 | 0.875 | 0.500 |
| 0.55 | 0.88 | 0.60 | 0.833 | 0.636 |
| **0.60** | **0.80** | **0.60** | **0.833** | **0.636** |
| 0.65 | 0.76 | 0.60 | 0.812 | 0.727 |
| 0.70 | 0.72 | 0.60 | 0.792 | 0.818 |
| 0.75 | 0.68 | 0.60 | 0.771 | 0.818 |
| 0.80 | 0.68 | 0.60 | 0.771 | 0.818 |
| 0.85 | 0.68 | 0.70 | 0.667 | 0.864 |
| 0.90 | 0.64 | 0.80 | 0.583 | 0.864 |
| 0.95 | 0.44 | 0.90 | 0.438 | 0.909 |
| 1.00 | 0.00 | 1.00 | 0.000 | 1.000 |

Validation set: 25 OSA, 10 non-OSA. Youden thresholds: validation 0.505 (sens 0.92, spec 0.60, J = 0.52); test 0.727 (sens 0.792, spec 0.818, J = 0.61).

**S2 Table.** Threshold table of Sensitivity and Specificity for Xception fold 4.

| **Threshold** | **Val sens** | **Val spec** | **Test sens** | **Test spec** |
|---|---|---|---|---|
| 0.00 | 1.000 | 0.000 | 1.000 | 0.000 |
| 0.05 | 1.000 | 0.273 | 0.958 | 0.318 |
| 0.10 | 1.000 | 0.364 | 0.958 | 0.409 |
| 0.15 | 1.000 | 0.545 | 0.833 | 0.409 |
| 0.20 | 1.000 | 0.545 | 0.792 | 0.455 |
| 0.25 | 1.000 | 0.545 | 0.771 | 0.500 |
| **0.30** | **1.000** | **0.545** | **0.771** | **0.636** |
| 0.35 | 0.958 | 0.545 | 0.708 | 0.636 |
| 0.40 | 0.958 | 0.636 | 0.708 | 0.682 |
| 0.45 | 0.958 | 0.636 | 0.646 | 0.682 |
| 0.50 | 0.958 | 0.636 | 0.583 | 0.682 |
| 0.55 | 0.875 | 0.727 | 0.583 | 0.682 |
| 0.60 | 0.875 | 0.727 | 0.542 | 0.682 |
| 0.65 | 0.792 | 0.727 | 0.542 | 0.773 |
| 0.70 | 0.750 | 0.818 | 0.500 | 0.773 |
| 0.75 | 0.750 | 0.818 | 0.458 | 0.864 |
| 0.80 | 0.500 | 0.818 | 0.417 | 0.864 |
| 0.85 | 0.417 | 0.909 | 0.375 | 0.909 |
| 0.90 | 0.292 | 0.909 | 0.292 | 0.955 |
| 0.95 | 0.083 | 1.000 | 0.125 | 0.955 |
| 1.00 | 0.000 | 1.000 | 0.000 | 1.000 |

Youden thresholds: validation 0.51 (sens 0.958, spec 0.727, J = 0.686); test 0.307 (sens 0.771, spec 0.636).

**S3 Table.** Inter-Annotator Agreement on OSA Region of Interests.

| **Case** | **Score** | **Dice 1-2** | **Dice 1-3** | **Dice 2-3** | **Dice mean** |
|---|---|---|---|---|---|
| 1 | 0.9752 | 0.8728 | 0.9064 | 0.8755 | 0.8849 |
| 2 | 0.9881 | 0.8888 | 0.9059 | 0.8876 | 0.8941 |
| 3 | 0.9949 | 0.8774 | 0.8749 | 0.9012 | 0.8845 |
| 4 | 0.8683 | 0.8459 | 0.9190 | 0.8983 | 0.8877 |
| 5 | 0.9837 | 0.8959 | 0.9207 | 0.9310 | 0.9159 |
| 6 | 0.9899 | 0.8880 | 0.8772 | 0.9238 | 0.8963 |
| 7 | 0.9599 | 0.8912 | 0.8448 | 0.8856 | 0.8738 |
| 8 | 0.9269 | 0.8339 | 0.8780 | 0.8678 | 0.8599 |
| 9 | 0.9622 | 0.8926 | 0.8994 | 0.9158 | 0.9026 |
| 10 | 0.6472 | 0.8929 | 0.8866 | 0.9200 | 0.8998 |
| 11 | 0.9969 | 0.9029 | 0.9160 | 0.9339 | 0.9176 |
| 12 | 0.9278 | 0.8464 | 0.8459 | 0.8873 | 0.8599 |
| 13 | 0.2631 | 0.8604 | 0.8433 | 0.9015 | 0.8684 |
| 14 | 0.9478 | 0.8852 | 0.9133 | 0.8990 | 0.8992 |
| 15 | 0.2961 | 0.8423 | 0.8426 | 0.8998 | 0.8616 |
| 16 | 0.1630 | 0.8549 | 0.8300 | 0.9077 | 0.8642 |
| 17 | 0.9970 | 0.9020 | 0.8861 | 0.9096 | 0.8992 |
| 18 | 0.9538 | 0.8754 | 0.8981 | 0.8576 | 0.8770 |
| 19 | 0.9781 | 0.8789 | 0.8748 | 0.9165 | 0.8901 |
| 20 | 0.7267 | 0.8866 | 0.9089 | 0.9004 | 0.8986 |
| 21 | 0.9875 | 0.8645 | 0.8901 | 0.9032 | 0.8859 |
| 22 | 0.9920 | 0.9266 | 0.9065 | 0.9049 | 0.9127 |
| 23 | 0.6799 | 0.8765 | 0.8593 | 0.8861 | 0.8740 |
| 24 | 0.3953 | 0.8786 | 0.8477 | 0.8911 | 0.8725 |
| 25 | 0.9487 | 0.9249 | 0.9019 | 0.9053 | 0.9107 |
| 26 | 0.9400 | 0.8806 | 0.8779 | 0.9003 | 0.8862 |
| 27 | 0.9603 | 0.9060 | 0.9267 | 0.9147 | 0.9158 |
| 28 | 0.5349 | 0.8524 | 0.8971 | 0.8533 | 0.8676 |
| 29 | 0.8449 | 0.8984 | 0.8842 | 0.9385 | 0.9070 |
| 30 | 0.6837 | 0.8114 | 0.8963 | 0.8415 | 0.8497 |
| 31 | 0.1809 | 0.9039 | 0.9232 | 0.9017 | 0.9096 |
| 32 | 0.1590 | 0.8534 | 0.8724 | 0.8559 | 0.8606 |
| 33 | 0.0370 | 0.8660 | 0.9002 | 0.9139 | 0.8933 |
| 34 | 0.1352 | 0.8748 | 0.8700 | 0.8588 | 0.8679 |
| 35 | 0.6439 | 0.8257 | 0.8739 | 0.8891 | 0.8629 |
| 36 | 0.5342 | 0.8659 | 0.9050 | 0.9144 | 0.8951 |
| 37 | 0.1223 | 0.9137 | 0.8903 | 0.8914 | 0.8984 |
| 38 | 0.5160 | 0.8828 | 0.9155 | 0.9080 | 0.9021 |
| 39 | 0.0441 | 0.8650 | 0.8960 | 0.8535 | 0.8715 |
| 40 | 0.6550 | 0.8137 | 0.8668 | 0.8987 | 0.8597 |

*Note: Cases are numbered 1-40 for this study only; Cases are not linked to patient records*

**S4 Table.** Xception partition models: AUC and operating points.

| **A. Validation and Test AUC by partition.** |  |  |  |  |  |  |
| **Partition** | **Validation AUC (rank)** | **Test AUC (rank)** | **Test − validation** | **Above mean on both?** |  |  |
|---|---|---|---|---|---|---|
| 0 | 0.734 (4) | 0.797 (2) | +0.063 | No |  |  |
| 1 | 0.792 (2) | 0.741 (4) | −0.051 | No |  |  |
| 2 | 0.693 (5) | 0.759 (3) | +0.066 | No |  |  |
| **3 (recommended)** | 0.784 (3) | **0.834 (1)** | +0.050 | **Yes** |  |  |
| 4 (comparison) | **0.852 (1)** | 0.736 (5) | −0.116 | No |  |  |
| Mean ± SD | 0.771 ± 0.060 | 0.773 ± 0.042 | - | - |  |  |
| *At each fold’s own validation Youden threshold (internal test, 48 OSA / 22 non-OSA)* |  |  |  |  |  |  |
| **B. Internal test performance at each partition model’s validation Youden threshold** |  |  |  |  |  |  |
| **Fold** | **Referable OSA detected** | **Non-Referrable OSA classified** | **Sensitivity** | **Specificity** | **Balanced accuracy** | **Meets sens ≥ 0.80?** |
| 0 | 24 | 19 | 0.500 | 0.864 | 0.682 | No |
| 1 | 32 | 15 | 0.667 | 0.682 | 0.674 | No |
| 2 | 35 | 15 | 0.729 | 0.682 | 0.705 | No |
| **3** | **42** | 11 | **0.875** | 0.500 | 0.688 | **Yes** |
| 4 | 28 | 15 | 0.583 | 0.682 | 0.633 | No |

## Notes

### Competing Interest Statement

The authors have declared no competing interest.

### Author Declarations

The study was approved by the Institutional Review Board of Chang Gung Medical Foundation, Taiwan (IRB No. 202501068B0), which waived the requirement for informed consent.

